# Demographic- and genotype-specific levels and longitudinal changes of plasma Alzheimer’s disease pathological markers in UK Biobank

**DOI:** 10.64898/2026.12.16.26370581

**Authors:** Yating You, Frederick K. Ho, Donald M. Lyall, Claire E. Hastie

## Abstract

**INTRODUCTION:** Plasma amyloid-β (Aβ), phosphorylated tau181(p-tau181), glial fibrillary acidic protein (GFAP), and neurofilament light (NfL) are purported biomarkers for Alzheimer’s disease (AD)-related pathology. However, little is known about what constitutes typical age-related biomarker levels and change, whether these exhibit specific acceleration points, and how they differ by demographics and *APOE* genotypes.

**METHODS:** We included 1008 UK Biobank participants with at least one plasma AD biomarker at baseline; of these, repeated biomarker data were available for 997 to 1004 participants with a median follow-up of 2.75 years. We assessed the relations of age, sex, *APOE* ε4 status with levels and longitudinal change of AD biomarkers using linear regression.

**RESULTS:** Older age was associated with higher baseline levels of Aβ40, Aβ42, p-tau181, NfL, GFAP and lower Aβ42/40 ratio and greater increases in Aβ40, p-tau181, NfL and GFAP. Female sex exhibited lower p-tau181 levels and greater decline, but higher GFAP levels and greater increase. *APOE* ε4 carriership was associated with lower levels of Aβ42, Aβ42/40 ratio, alongside higher levels of p-tau181 and GFAP, whereas specifically associated with greater increase in GFAP. Age-stratified analyses demonstrated that females showed greater increase in GFAP before age 65 and ε4 carriers exhibited lower Aβ42 levels after age 65.

**DISCUSSION:** Older age is associated with higher levels, and greater increases in most plasma AD biomarkers, whereas sex and *APOE* genotypic differences are biomarker-specific. These findings could refine risk stratification in preclinical populations by accounting for demographic and genetic impacts on plasma biomarker profiles, thereby supporting earlier detection.

## Background

Alzheimer’s disease (AD), accounting for 60% to 70% of dementia cases, affected more than 57 million people worldwide in 2021[1]. With population aging, this number is estimated to increase by 10 million annually[1]. AD is a progressive neurodegenerative disorder characterised by impaired cognition and behavioural disturbances[2]. A diagnosis of AD currently relies on positron emission tomography (PET), or assessment of amyloid beta (Aβ) and phosphorylated Tau (p-tau) in the cerebrospinal fluid (CSF), but these tools are limited by high costs, invasiveness and limited accessibility[3]. Although the accumulation of amyloid plaques and neurofibrillary tangles commences decades before the clinical symptoms of AD[4], many individuals are diagnosed at an advanced disease stage that leads to late interventions and poor clinical prognosis[5]. Thus, identifying distinct biomarker profiles for the early detection of AD pathology and timely diagnosis would enable related interventions.

Blood-based biomarkers have been emerging to aid the diagnosis of AD[6]. Aβ is the main pathological hallmark of AD, being hypothesised to be deposited in the form of plaques, leading to p-tau and in turn the formation of neurofibrillary tangles in the central nervous system, driving neurodegeneration[7]. Plasma Aβ42 and Aβ42/40 ratio are decreased in the blood in AD[8]. Aβ42 decreases due to its oligomerisation and sequestration into plaques in the brain[9], whereas the abundance of Aβ40 remains unchanged until late stages[10]. Normalising Aβ42 to Aβ40 accounts for inter-individual differences in baseline Aβ levels[9], making it more accurate than Aβ42 alone. Plasma p-tau181 shows high concordance with levels of brain amyloid and have excellent diagnostic performance for differentiating individuals with AD from other types of dementia in the preclinical stage of AD[11, 12]. Bloodborne neurofilament light chain (NfL) levels provide a direct measure of neurodegeneration, but are non-specific for AD[13], which are observed higher in both prodromal AD and AD dementia[14]. Glial fibrillary acidic protein (GFAP) is a marker of astroglial activation and neuroinflammation, whose concentrations are elevated in early AD stage[15, 16].

Age is the greatest risk factor for AD, with prevalence increasing from approximately 5% of individuals aged 65-74, 13.1% of those aged 75-84, to 33.3% of those aged 85 and above[17, 18]. The *apolipoprotein E* gene (*APOE*) ε4 allele is the strongest genetic risk factor for AD, which is estimated to contribute to 56.9% of neuropathologically confirmed AD burden[19]. Our previous study reported that *APOE* ε4 advanced the timing of AD diagnosis by 6.65 years compared with the ε3ε3 genotype[20]. Sex is also an important factor in AD, highlighting greater vulnerability to certain risk factors among females, including *APOE* ε4 as well as higher burdens of tau pathology[21], neurodegeneration and faster disease progression[22]. However, findings regarding the effects of age[23, 24], sex[22, 25], and *APOE* ε4[12, 26] on plasma AD biomarkers remain inconsistent due to varying sample characteristics or insufficient statistical power related to small sample sizes. Furthermore, little is known about what constitutes typical age-related biomarker levels and change, whether these exhibit specific acceleration points, and how they differ by demographics and *APOE* genotypes. Characterising these levels and change of AD biomarkers by demographic and genotypes is critical for identifying people who might require clinical investigation.

Therefore, leveraging UK Biobank data with repeated plasma AD biomarkers, including Aβ40, Aβ42, Aβ42/40 ratio, p-tau181, NfL, and GFAP, we aim to examine whether age, sex, *APOE* ε4 status and their interactions are associated with baseline concentration levels of these biomarkers, and their longitudinal changes among cognitively normal adults.

## Methods

### Study design and participants

Between 2006 and 2010, over half million participants aged 37-73 years were recruited to UK Biobank. They attended one of 22 assessment centres throughout the UK and completed sociodemographic, health, and lifestyle assessments. From 2014 to 2021, a subgroup imaging study was initiated with 49,000 participants undergoing brain MRI scans and blood sample collection[27]. Between 2021 to 2022, the processed samples originated from about 3200 participants who attended a repeat imaging visit. For detailed information about the repeat imaging study, please refer to Resources 2120 and Field 41000 (further details are provided in the online documentation: biobank.ndph.ox.ac.uk/ukb/ukb/docs/casecontrol_covidimaging.pdf).

We focused on relevant demographic variables of age at time of first measurement, male/female sex, *APOE* ε4 status and plasma AD biomarkers at the first imaging visit and longitudinal changes between two imaging visits. The remaining available sample size was 1246 participants. Participants who reported chronic neurological diseases that could directly affect cognitive function were excluded (**Table S1**). After controlling quality for *APOE* genotypes and excluding individuals of non-white British ethnicity to minimise population stratification, and those with missing data on age, sex, or other covariates, data varied from 1003 to 1007 participants based on their availability in at least one of the six outcome plasma AD biomarkers (Aβ40, Aβ42, Aβ42/40 ratio, p-tau181, NfL, GFAP). Follow-up biomarker data were available for 997 to 1004 participants. **Figure 1** shows the timelines and flowchart of participant selection for this study.

**Figure 1.**
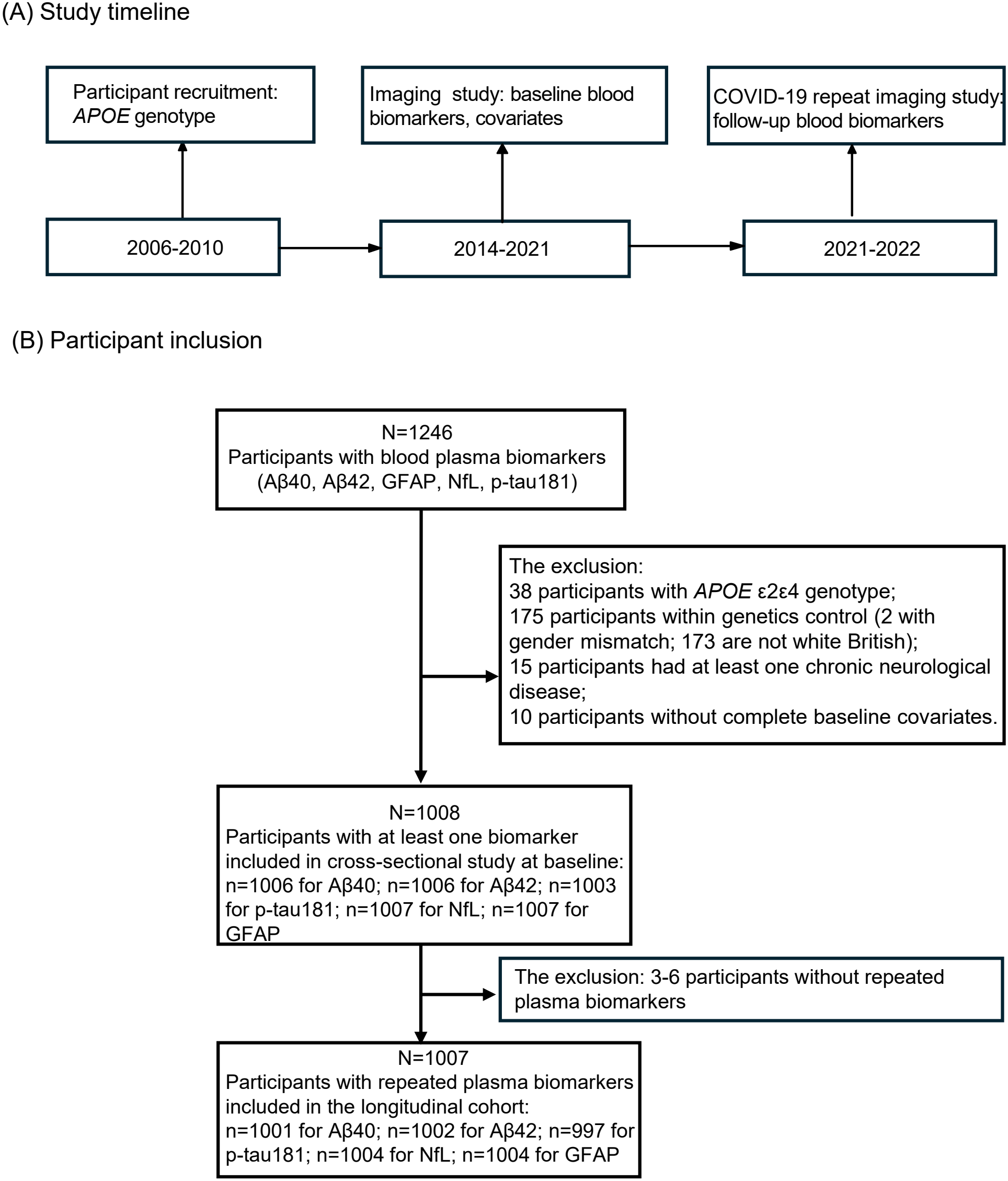
Participant inclusion timeline (A) and flowchart (B) summarizing participant selection and inclusion processes, including the reasons excluding participants.

### *APOE* genotyping

UKB genotyping was conducted by Affymetrix using a bespoke BiLEVE Axiom array for ∼50k participants and the remaining 450k on the Affymetrix UKB Axiom array. All genetic data were quality controlled by UKB[28]. Single nucleotide polymorphisms for rs7412 and rs429358, were used to determine *APOE* genotypes[29]. To maximize statistical power, we collated the *APOE* genotypes and used an *APOE* ε4+ (ε3ε4 and ε4ε4) versus ε4- (ε2ε2, ε2ε3, and ε3ε3) as the main model, because only 2% of the cohort were ε4 homozygotes[30]. The rare ε2ε4 genotype was removed because it had both potentially risk-conferring and protective alleles[31]. We also classified *APOE* ε4 allelic dosage based on having zero, one, or two of the ε4 alleles for the additional analyses.

### Measurements of plasma AD biomarkers

Blood samples were collected into tubes coated with ethylenediaminetetraacetic acid (EDTA) and centrifuged at 2500g for 10 min at 4 °C to isolate plasma[32]. Subsequently, the supernatant was then divided into aliquots and stored at −80 °C as soon as possible until further processing. The EDTA plasma samples were transported on dry ice to the University College London UK Dementia Research Institute Fluid Biomarker Lab for assaying. The concentrations of plasma AD-related biomarkers were quantified using the single molecule array (Simoa) HD-X platform. Specifically, plasma p-tau181 was measured using the Simoa P-tau 181 V2 Advantage Assay whereas plasma Aβ40, Aβ42, GFAP, and NfL were measured using the Neurology 4-Plex E kit. The Aβ42/40 ratio was calculated by dividing the concentration of Aβ42 by that of Aβ40. Detailed sample processing, quality control, and storage procedures have been previously reported[33].

### Assessment of covariates

We considered the following factors assessed at the first imaging visit as covariates, including genetic covariates (genetic arrays and the first ten principal components for population stratification), smoking status (never; former; and current), assessment centres (n=3), and Townsend deprivation index. The deprivation index was derived from the postcode of residence[34], and a higher value indicated higher levels of area-based socioeconomic deprivation.

### Statistical analysis

Descriptive analyses were conducted to examine the differences of characteristics of baseline participants by sex. To address skewed distributions, log-transformation was applied to baseline biomarkers of Aβ42/40 ratio, p-tau181, NfL, and GFAP and their longitudinal changes (calculated by subtracting log-transformed concentrations at baseline from those at the second visit), while raw values were used for Aβ40, Aβ42 in the statistical analyses. We employed t-test to compare continuous variables and chi-square test for categorical variables. The mean and standard deviation (SD) were presented for the continuous variables and the number and percentage for categorical variables.

Both baseline plasma AD biomarkers (Aβ40, Aβ42, Aβ42/40 ratio, p-tau 181, NfL, and GFAP) and their longitudinal changes were the dependent variables, with age, sex, and *APOE* ε4 status serving as the independent variables. To account for the nonlinear associations of age across the mid- and late-life span, with baseline AD biomarkers concentrations and longitudinal changes, age (in years) was modelled as a four-degree restricted cubic spline with overall and non-linear *P* values being reported[35]. The knots were placed at the 5^th^, 35^th^, 65^th^, 95^th^ percentiles (corresponding to ages 49, 56, 62, 73 yrs for cross-sectional cohort, and ages 49, 56, 62-63, 73 yrs for longitudinal change cohort). The number of knots was determined by comparing Akaike Information Criterion (AIC) values across models with 3, 4, and 5 knots, where four knots provided optimal model fit (**Table S2**). Linear regression models were subsequently used to quantify the associations of age, sex and *APOE* ε4 status (ε4+ vs. ε4-) with baseline biomarker levels and their longitudinal change, adjusting for deprivation index, smoking status, assessment centre, genetic arrays and the first ten principal components, additionally for time intervals in the longitudinal change models. To explore potential ε4 dose-dependent effects on biomarkers and their longitudinal changes, the aforementioned methods were repeated using the *APOE* ε4 allelic dosage (0, 1, and 2) instead of ε4 status as the additional analyses. We further tested the two-way interaction involving the interaction terms of age group (≤65 years as younger adults versus > 65 years as older adults) ×sex (female versus male)[36], age group ×*APOE* ε4 status (ε4+ versus ε4-), and *APOE* ε4 status ×sex on plasma AD biomarkers and their longitudinal changes based on the aforementioned models. Subgroup analyses were conducted after significant interactions. To facilitate comparisons across different scales and obtain standardised betas, all continuous dependent variables were standardised into z-scores before being included in the models. Both unstandardised and standardised betas for each biomarker are reported.

Analyses were conducted in Stata version 18.0 and R (version 4.2.3). Two-sided P values and the Benjamini-Hochberg adjusted q values are reported, using a threshold of 0.05. The q value < 0.05 is considered statistically significant.

## Results

### Baseline characteristics of participants

Of a total of 1008 baseline participants (mean age: 59.76 yrs, 53.8% females), 26.2% had at least one *APOE* ε4 allele and the median follow-up duration was 2.75 years (range: 1.04-7.22) (**Table1**). Compared with females, male participants were older, more likely to smoke and had higher concentration levels of p-tau181. However, there were no significant sex differences in deprivation or *APOE* ε4 status. The correlation between Aβ42 and Aβ40 was high (rho= 0.68, p<0.001), followed by GFAP and NfL (rho=0.54, p<0.001), and there were no significant correlations among p-tau181 and Aβ (p>0.05) in **FigureS1**.

**Table 1.** Characteristics of baseline participants.

|  | Female | Male | Total | *P*-value† |
|---|---|---|---|---|
| **Age (yrs), mean (SD)** | 58.85 (6.76) | 60.83 (7.96) | 59.76 (7.40) | **<0.001\*** |
| **Deprivations, n (%)** |  |  |  | 0.745 |
| Q1 (least deprived) | 105(19.4) | 97(20.8) | 202(20) |  |
| Q2 | 109(20.1) | 94(20.2) | 203(20.1) |  |
| Q3 | 102(18.8) | 98(21) | 200(19.8) |  |
| Q4 | 111(20.5) | 91(19.5) | 202(20) |  |
| Q5 (most deprived) | 115(21.2) | 86(18.5) | 201(19.9) |  |
| **Smoking status, n (%)** |  |  |  | **0.015\*** |
| Never | 368(67.9) | 282(60.5) | 650(64.5) |  |
| Current/Former | 174(32.1) | 184(39.5) | 358(35.5) |  |
| ***APOE* ε4 status, n (%)** |  |  |  | 0.385 |
| ε4- | 394(72.7) | 350(75.1) | 744(73.8) |  |
| ε4+ | 148(27.3) | 116(24.9) | 264(26.2) |  |
| ***APOE* ε4 allelic dosage, n(%)** |  |  |  | 0.594 |
| 0 | 394(72.7) | 350(75.1) | 744(73.8) |  |
| 1 ε4 allele | 139(25.6) | 107(23) | 246(24.4) |  |
| 2 ε4 alleles | 9(1.7) | 9(1.9) | 18(1.8) |  |
| **Plasma Alzheimer's disease biomarkers, mean [SD]** |  |  |  |  |
| Aβ40 (pg/mL) | 85.80 (19.57) | 87.66 (20.78) | 86.66 (20.15) | 0.145 |
| Aβ42 (pg/mL) | 6.47 (1.52) | 6.43 (1.56) | 6.45 (1.54) | 0.712 |
| Aβ42/40 | 0.08 (0.02) | 0.08 (0.02) | 0.08 (0.02) | 0.051 |
| p-tau181 (pg/mL) | 2.07 (1.59) | 2.34 (2.02) | 2.20 (1.80) | **<0.001\*** |
| NfL (pg/mL) | 13.62 (5.62) | 14.19 (6.75) | 13.88 (6.17) | 0.260 |
| GFAP (pg/mL) | 90.90 (44.61) | 85.79 (44.14) | 88.54 (44.44) | **0.037** |

Note: Bold type indicates p < 0.05 and asterisks indicate q <0.05. †. *P*-value are derived from chi-square tests for categorical variables, and t-test to compare continuous variables. Raw values were used for Aβ40, Aβ42, whereas log-transformed values were used for the Aβ42/40 ratio, p-tau181, NfL, and GFAP. SD, standard deviation; *APOE*, apolipoprotein E; Aβ, amyloid beta; p-tau, phosphorylated Tau; NfL, neurofilament light; GFAP, glial fibrillary acidic protein.

Baseline plasma AD biomarkers, and longitudinal change over age in the mid-and late-life span

In **Figure2A**, plasma Aβ40, Aβ42, p-tau181, NfL and GFAP increased, and Aβ42/40 ratio decreased monotonically over participants’ cross-sectional age (p overall<0.001, q<0.001). Specifically, Aβ40 exhibited a nominal non-linear association with age (p non-linear=0.013, q=0.078), showing an initial increase up to age 56, remaining relatively flat between 56 and 62 years, and then increasing more steeply to 80 years. Moreover, with age increasing, longitudinal changes of plasma Aβ40, Aβ42, p-tau181, NfL and GFAP were significantly increased (p overall<0.001, q<0.001) in **Figure2B**.

**Figure 2.**
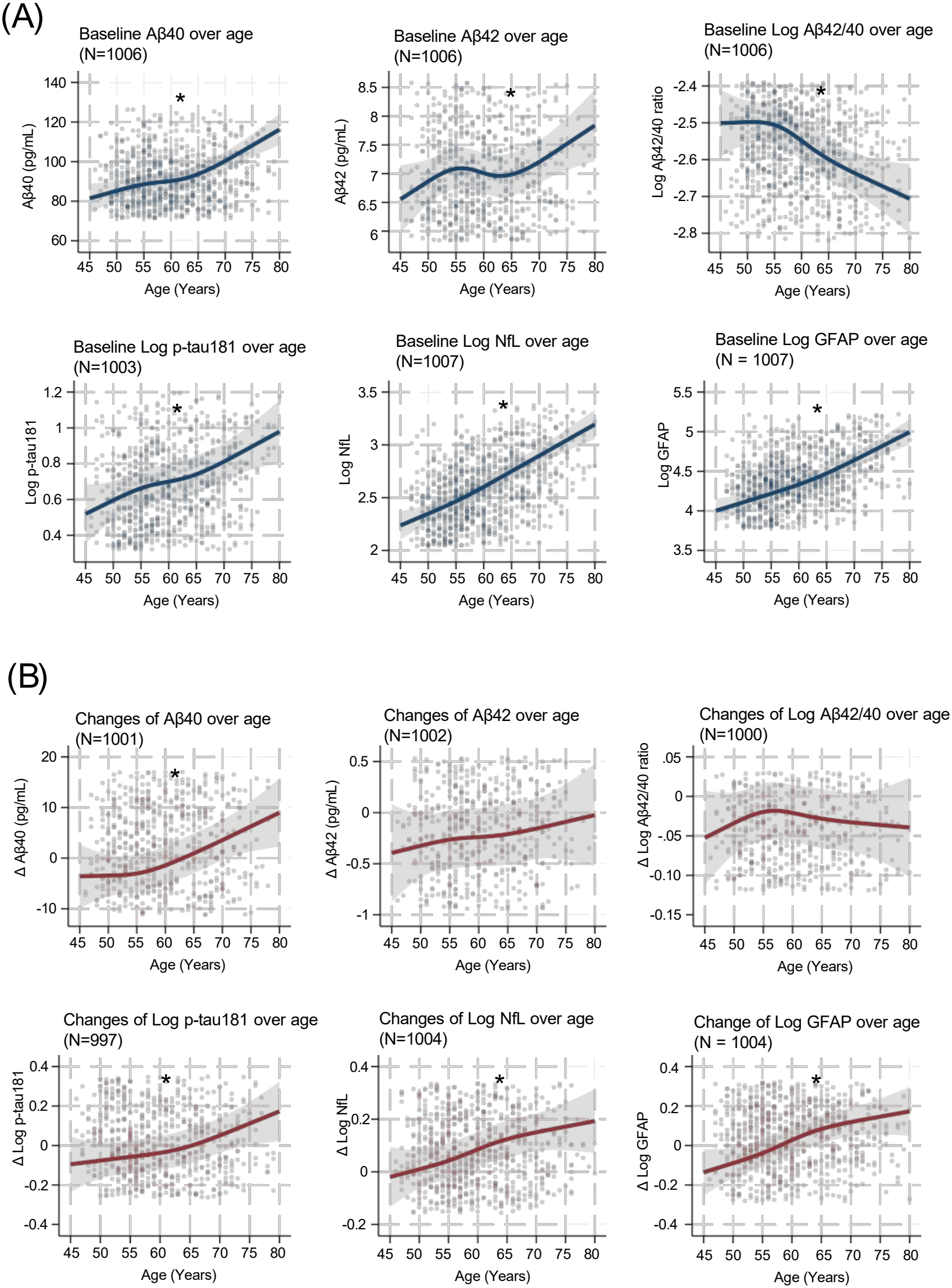
Baseline plasma Alzheimer’s disease biomarkers (A) and their longitudinal changes (B) over age across the mid-and late-life span Note: Asterisks indicate *P* overall <0.05, q overall <0.05. Age (in years) was modelled as a four-knot restricted cubic spline, adjusted for sex, *APOE* ε4 status, deprivation index, smoking status, assessment centres, genetic arrays and the first ten principal components. Aβ, amyloid beta; p-tau, phosphorylated Tau; NfL, neurofilament light; GFAP, glial fibrillary acidic protein.

Associations of age, sex, and *APOE* ε4 status with levels and change of plasma AD biomarkers

### Baseline age-related differences

Age was associated with all baseline biomarker levels in **Figure3**, showing higher levels of Aβ40, Aβ42, p-tau181, NfL and GFAP, but lower levels of Aβ42/40 ratio (all p<0.05, q<0.05). The standardised betas ranged from 0.011 to 0.071, with the largest effect size on NfL (standardised beta: 0.071, 95%CI 0.063 to 0.079) and the smallest on Aβ42 (0.011, 0.002 to 0.019). Older baseline age was significantly associated with most subsequent longitudinal changes of biomarkers in **Figure3**, showing greater increases in Aβ40, p-tau181, NfL and GFAP (all p<0.001, q<0.001). The standardised betas ranged from 0.018 to 0.035 (p<0.001, q<0.001), with the largest effect size on GFAP (0.035, 0.026 to 0.045) and the smallest on p-tau181 (0.018, 0.009 to 0.026). However, older age was associated with greater increase of Aβ42 nominally and non-significant with change of Aβ42/40 ratio. Unstandardised betas are reported in **TableS3.**

**Figure 3.**
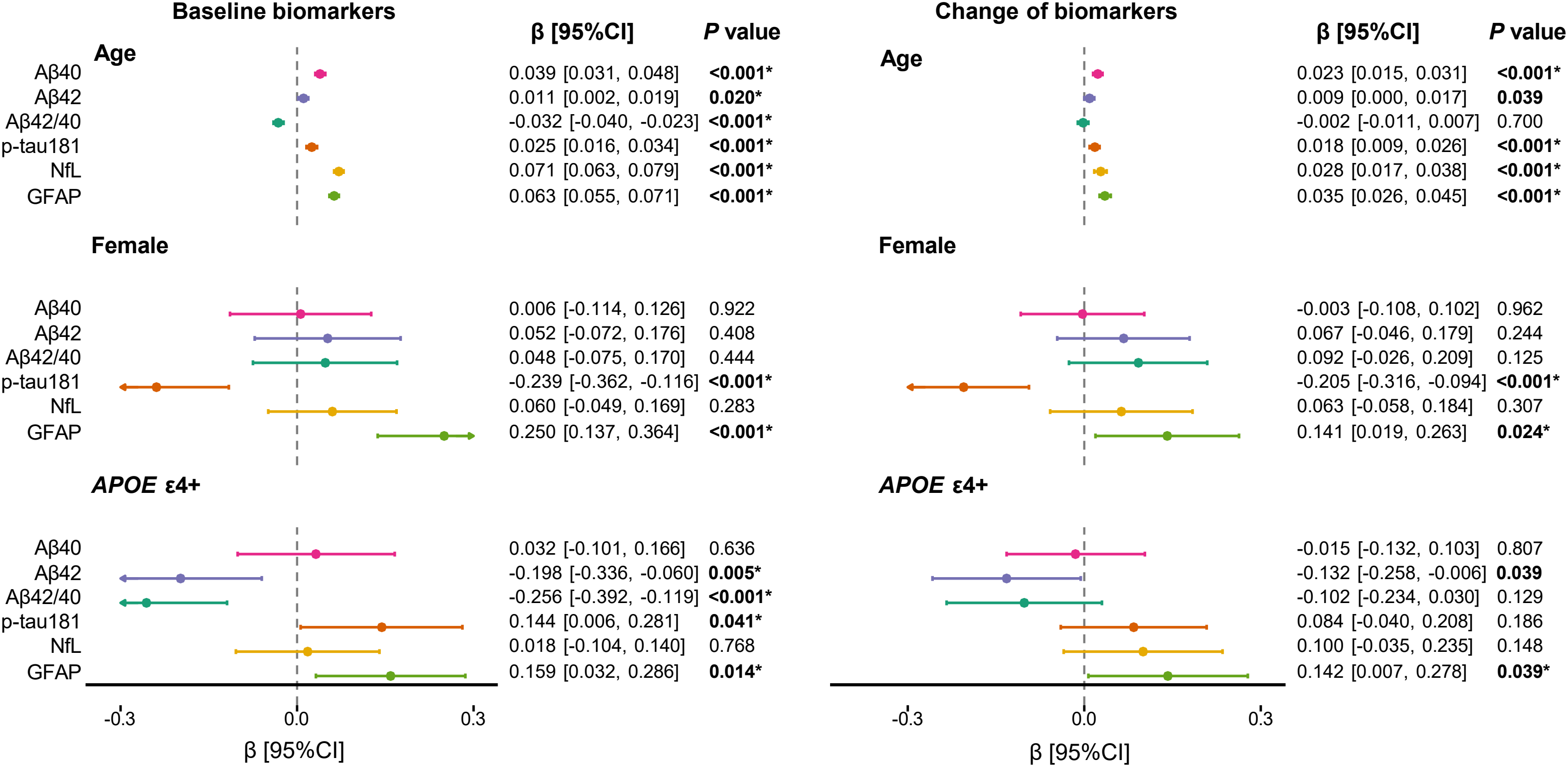
Associations of age, sex, and *APOE* ε4 status with plasma Alzheimer’s disease biomarkers Note: Standardised betas and 95% confidence intervals were derived from linear regression models on baseline biomarkers, and their longitudinal changes of z-scores, adjusted for deprivation index, smoking status, assessment centres, genetic arrays and the first ten principal components, and additionally adjusted time intervals in longitudinal change models. Age model was adjusted for sex and *APOE* ε4 status; sex model was adjusted for age and *APOE* ε4 status with male as reference; *APOE* ε4 status model was adjusted age and sex with *APOE* ε4 non-carriers as reference. Bold type indicates *P* < 0.05 and asterisks indicate q <0.05. Aβ, amyloid beta; p-tau, phosphorylated Tau; NfL, neurofilament light; GFAP, glial fibrillary acidic protein.

### Sex differences

Compared with male sex, female was significantly associated with lower levels of p-tau181 (standardised beta: −0.239, 95%CI −0.392 to −0.119) and higher levels of GFAP (0.250, 0.137 to 0.364) (p<0.001, q<0.001). Moreover, females were also associated with greater reduction in p-tau181 (−0.205, −0.316 to −0.094, p<0.001, q<0.001) and increases in GFAP (0.141, 0.019, 0.263) (p=0.024, q=0.036) in **Figure3**. Corresponding unstandardised estimates are reported in **TableS3**.

### APOE ε4 status differences

*APOE* ε4+ was associated with most baseline biomarker levels, showing lower levels of Aβ42 (standardised beta: −0.198, 95%CI −0.336 to −0.060), Aβ42/40 ratio (−0.256, −0.392 to −0.119), and higher levels of p-tau181 (0.144, 0.006 to 0.281) and GFAP (0.159, 0.032 to 0.286) (all p<0.05, q<0.05) in **Figure3**. However, ε4+ was specifically significantly associated with greater increase in GFAP (0.142, 0.007 to 0.278, p=0.039, q=0.039). Additionally, the *APOE* ε4 allelic dosage showed a dose-dependent association with Aβ 42/40 ratio, with lower levels observed in both one allele (−0.235, −0.375 to −0.094, p= 0.001, q= 0.002), and two alleles (−0.534, −0.990 to −0.078, p=0.022, q= 0.022) compared to non-carriers in **TableS4**.

### Interactions

Significant two-way interactions were identified in **TableS5** between age group and sex on Aβ40 levels (**FigureS2)**, age group and *APOE* ε4 status on Aβ42 levels (**FigureS3**), sex and *APOE* ε4+ status on NfL levels (**FigureS4),** age group and sex in longitudinal changes of GFAP (**FigureS5**) (all p <0.05, q <0.05). In contrast, no significant interactions were observed between age group and *APOE* ε4 status (**FigureS6**) or sex and *APOE* ε4 status (**FigureS7**) on longitudinal changes. From subgroup analyses in **TableS6**, compared with males, females showed lower Aβ40 levels among older adults (**Figure4A**) and ε4+ was associated with lower NfL among males, compare with ε4- (**Figure4B**). However, both associations did not survive correction for multiple testing (q>0.05). Compared with *APOE* ε4-, ε4+ was associated with lower level of Aβ42 (standardised beta: 0.503, 95%CI −0.803 to −0.204, p= 0.001, q=0.002) in older adults (>65 yrs) as shown in **Figure4C**. Compared with males, females exerted greater increase in GFAP (0.204, 0.073 to 0.335, p=0.002, q=0.004) among younger adults in **Figure4D**, whereas this sex-specific difference was not significant among older adults.

**Figure 4.**
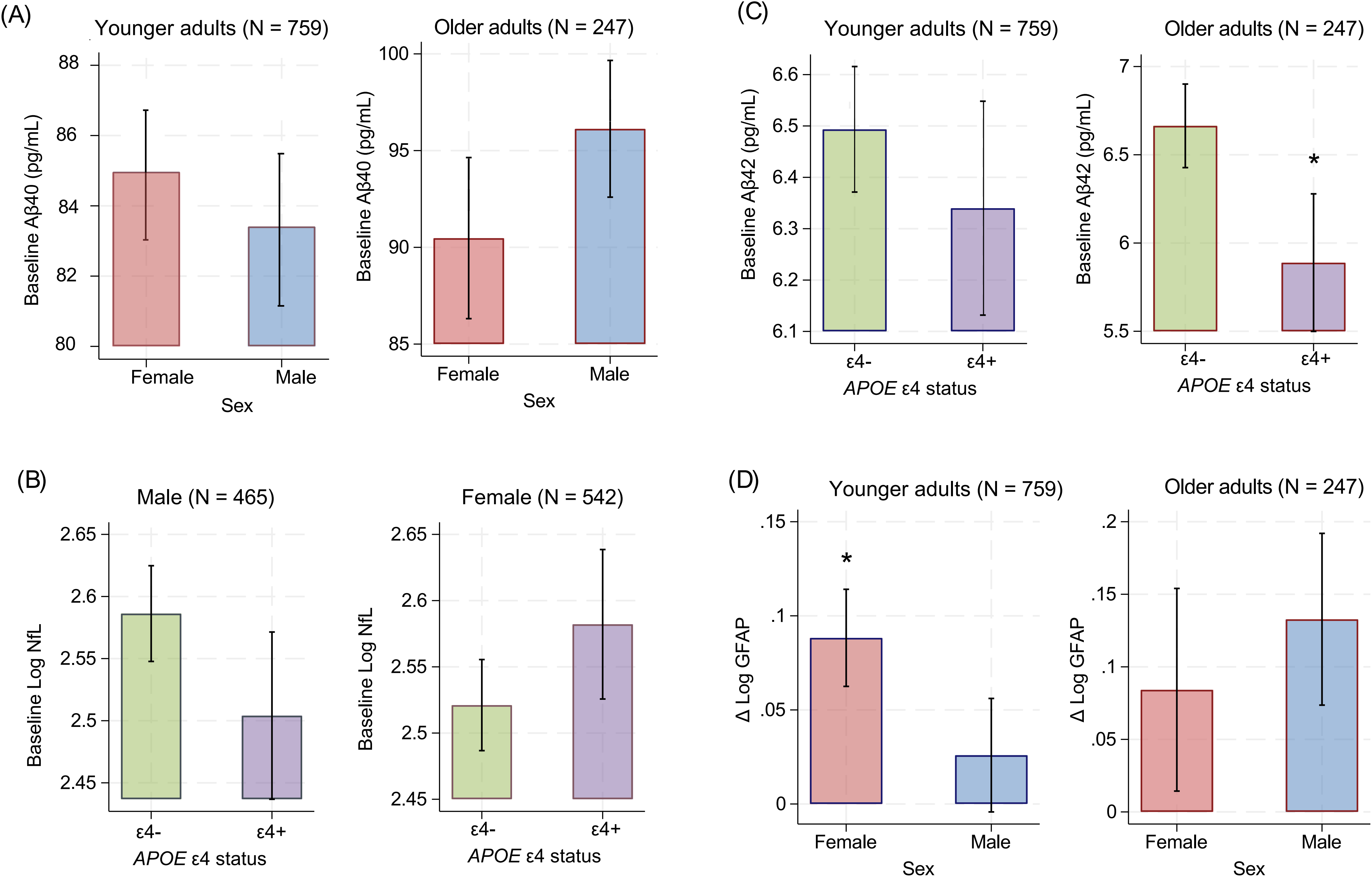
Subgroup analyses stratified by age group (younger adults [aged 46-65 yrs] versus older adults [aged over 65 yrs]) on baseline Aβ40 (A), Aβ42 (C) and by sex on baseline log NfL (B), and by age group on changes of log GFAP (D). Note: Beta and 95% confidence intervals were derived from linear regression models, adjusted for deprivation index, smoking status, assessment centres, genetic arrays and the first ten principal components. Asterisks indicate *P* < 0.05 and q <0.05. Aβ, amyloid beta; NfL, neurofilament light; GFAP, glial fibrillary acidic protein.

## Discussion

In this study, we found that older age is associated with higher levels of most plasma AD biomarkers, fundamentally, and greater longitudinal increases across the middle and late life. Female sex shows lower levels and greater reduction in p-tau181, whereas higher levels and greater increase in GFAP, versus male. *APOE* ε4+ is associated with lower levels of Aβ42 and Aβ42/40 ratio, higher levels of p-tau181 and GFAP, but greater increase specifically in GFAP, with an ε4 dose-dependent lower Aβ42/40 ratio. Additionally, females (versus males) showed greater increase in GFAP before age 65 and ε4 carriers (versus non-ε4 carriers) showed lower levels of Aβ42 after age 65.

### Comparison to other studies

In the current study, older age was associated with higher baseline levels of Aβ40 and Aβ42, and lower Aβ42/40 ratio. This is supported by another study that participants who converted to AD during the follow-up had higher baseline Aβ40 and Aβ42 levels[37]. However, a previous study reported conflicting results, for example, older age was correlated with lower levels of Aβ42, but not Aβ40 among 391 cognitively normal individuals[38], which might be explained by differences in sample size. Although imaging participants in UK Biobank are generally healthier than the general population[39], our findings likely capture true normative age-related biomarker patterns characterized by high levels of Aβ and lower Aβ42/40 ratio indicative of early, subclinical amyloid pathology. We also found that older age was associated with higher baseline NfL and GFAP levels, being consistent with a prior study[12]. However, further research involving larger cohorts across clinical stages of AD is still warranted to demonstrate the relationship between age and plasma amyloid.

We observed that older age was associated with greater subsequent increases in Aβ40 and nominal increase in Aβ42. These findings partly align with a previous study (N=530) showing both plasma Aβ40 and Aβ42 increased with age and both were positively correlated [23]. Likewise, we found strong baseline correlations between Aβ40 and Aβ42, suggesting that both Aβ peptides might follow parallel changes over time. However, another study involving 184 cognitively normal participants suggested older age is significantly associated with decreased concentration of CSF Aβ42, but not Aβ40[24]. This discrepancy may be partially explained by biological differences between CSF and plasma as well as the larger sample size in our study (N=1007 for longitudinal cohort), which provides higher statistical power to detect subtle changes. Furthermore, older age was associated with greater increase in p-tau181, NfL and GFAP, consistent with the prior study involving 373 older adults over the 4-year follow-up[12]. Our results affirmed that older age broadly influences plasma AD biomarkers levels and longitudinal accumulation across most biomarkers.

In terms of sex differences, females exhibited lower baseline levels and greater reduction in p-tau181, compared with males. This finding initially contrasts with previous evidence showing sex-specific modulation of cortical Aβ in p-tau, consequently facilitating faster neurofibrillary tangle progression in female individuals over time[40], as well as evidence indicating greater hippocampal atrophy and faster cognitive decline among females at higher levels of CSF tau[41]. However, participants in those previous studies were considerably older than ours, with mean age differences ranging from 10 to 14 years. This might suggest that we identified an earlier AD stage pattern occurring during mid and late life before amyloid pathology accelerates tau accumulation in females. While another study observed no significant sex difference in baseline and longitudinal changes of p-tau181 but within predominantly cognitively impaired participants[25], such inconsistencies may be attributed to survival bias, and potential attrition bias, as participants with high risk of AD may have dropped out or failed to complete follow-up. Consequently, further studies on sex differences in p-tau181 should be replicated in larger and population-based cohorts with longer follow-up periods. Females are found associated with higher baseline levels and greater increase of GFAP than males, consistent with previous studies[12]. Age group stratified analyses revealed a sex-specific age-dependent effect that midlife females showed greater increases in GFAP. These biomarker-specific sex difference might be driven by estrogen fluctuations in midlife transition during the perimenopause stage leading to neurological dysfunction[42], as well as in astrocytic responses to amyloid pathology, influencing downstream tau accumulation[43, 44].

We found *APOE* ε4+ was associated with lower baseline levels of Aβ42 and Aβ42/40 ratio as well as higher levels of p-tau181 and GFAP, aligning with a prior cross-sectional study[15]. Although NfL concentrations have previously been reported to be elevated in ε4 carriers compared to non-carriers[45], we did not find any significant associations between *APOE* ε4+ and NfL. A prevalence of 42% ε4 allele among the participants was observed[45], much higher than in our cohort (26%), which might reflect the pathological pathway rather than underlying association among general population. Moreover, NfL levels were observed higher in prodromal AD and AD dementia[15], whereas the participants in our study were likely in earlier or cognitive healthy stages. Consequently, our findings reveal a genotype-specific preclinical biomarker pattern.

We also found an ε4 dose-dependent lower Aβ42/40 ratios. This aligns with evidence suggesting compared to the ε3 homozygous, heterozygous and homozygous carriership of the ε4 allele confers a 2- to 3-fold and up to 13-fold increased risk of developing AD, respectively[46]. Additionally, ε4 carriers after age 65 showed lower Aβ42, compared with non-carriers in our study. This might reflect that the effect of *APOE* ε4 on the brain is age dependent rather than outright[47], where amyloid sequestration driven by *APOE* ε4 in midlife becomes robustly detectable and pronounced in late life.

Across follow-up, we found *APOE* ε4 carriers were specifically associated with greater increase in GFAP, being partly consistent with one study showing increase in GFAP and decrease in Aβ42/40 ratio versus non-carriers[26]. Although prior studies reported elevated levels of p-tau181 in both cross-sectional and longitudinal anslyses[12, 48], we did not find any longitudinal changes in p-tau181. This discrepancy might be explained by being restricted to only two assessment points in our study, whereas other studies might be limited by smaller sample sizes and insufficient statistical power. Further investigations with multiple visits and lager sample sizes are warranted to validate these findings.

### Limitations

A few limitations existed in our study. First, the generalisability of research findings from the UKB might be limited, considering that participants attending the imaging visit were slightly healthier than overall UKB sample[39]. Second, our results are based on participants from different baseline ages whose blood was collected at two time points rather than following the life course within individuals. Third, the short-term follow-up may not fully capture genuine disease progression because biomarkers typically begin to change 9 to 18 years prior to clinical diagnosis[49]. However, our study spans 34 years across the middle and late life, from age 46 to 80, providing a robust framework to characterise age-specific biomarker profiles. Fourth, recent studies highlight that p-tau217 is more sensitive to disease progression and amyloid pathology than p-tau181[50], but it was not accessible in the UKB. Thus, further study is needed of these biomarkers within more diverse datasets and longer follow-up duration. Fifth, we only included white-British participants. Further study stratified by ancestry on AD biomarkers is warranted as prior study reported *APOE* ε4 risk might varied by ancestry[46]. Last but not least, it should be noted that this sample was original selected for investigating the effect of Covid infection and therefore the longitudinal trajectories might not necessarily reflect changes that occur without infection[51].

### Implications

Our findings reveal distinct demographic- and genotype-specific patterns of plasma AD biomarkers. In clinical translation, blood biomarkers could serve as screening tools for participant recruitment across different disease stages for AD clinical trials, as specific plasma biomarkers or combinations represent distinct disease states[12]. Furthermore, characterising these biomarker profiles by demographic and genotype among cognitively healthy participants could support early risk stratification, help identify high-risk people for clinical investigation and enable timely interventions before the onset of clinical symptoms. Given that emerging pharmacological interventions for AD, such as lecanemab and donanemab, provide relatively moderate benefit in the early stage of AD but entail high cost[52] and low patient eligibility rates[53], accounting for demographic and genetic-specific biomarker profiles may help candidate selection for precise medicine. Addressing modifiable risk factors offer practical interventions for preserving cognition[54]. Further research could explore daily lifestyle factors-specific patterns across these AD biomarkers to guide lifestyle interventions.

## Conclusion

In conclusion, we demonstrate that older age is associated with higher levels, and increased accumulations of most plasma AD biomarkers. Sex differences are observed in p-tau181 and GFAP as well as *APOE* ε4 status difference in greater increase of GFAP. Specifically, age group-stratified analyses revealed that females (versus males) showed greater increase in GFAP before age 65, whereas ε4 carriers showed lower levels of Aβ42 after age 65. These findings reveal demographic- and genotype-specific plasma AD biomarker profiles, to refine risk stratification in preclinical populations, thereby supporting earlier detection.

## Data Availability

Data within this article can be requested from UK Biobank, found here: https://www.ukbiobank.ac.uk.

## Acknowledgements

The authors thank all participants and staff of the UK Biobank study. This work uses data provided by patients and collected by the NHS as part of their care and support. The UK Biobank was established by the Wellcome Trust, Medical Research Council, Department of Health, Scottish Government and Northwest Regional Development Agency. UK Biobank has also had funding from the Welsh Assembly Government and the British Heart Foundation. This research was completed using the UKB project number 17689.

## Consent Statement

All participants provided written informed consent. UK Biobank received ethical approval from the NHS North West Centre for Research Ethics Committee (REC number 11/NW/0382 and Ref 21/NW/0157).

