## Supplementary material for "Demographic- and genotype-specific levels and longitudinal changes of plasma Alzheimer’s disease pathological markers in UK Biobank": TableS1

**Institutions**

[1]School of Health and Wellbeing, University of Glasgow, United Kingdom G12 8TB

**†Corresponding authors**

Donald M. Lyall
School of Health and Wellbeing
University of Glasgow
Clarice Pears Building, Byres Road, G12 8TB
Email: Donald.Lyall@glasgow.ac.uk

Claire E. Hastie, PhD
School of Health and Wellbeing
University of Glasgow
Clarice Pears Building, Byres Road, G12 8TB
Email: Claire.Hastie@glasgow.ac.uk

Figure S1. Pearson correlation between baseline plasma Alzheimer’s disease biomarkers

Figure S2. Interactions of age group and sex on baseline plasma Alzheimer’s disease biomarkers

Figure S3. Interactions of age group and *APOE* ε4 status on baseline plasma Alzheimer’s disease biomarkers

Figure S4. Interactions of sex and *APOE* ε4 status on baseline plasma Alzheimer’s disease biomarkers

Figure S5. Interactions of age group and sex on plasma Alzheimer’s disease biomarkers longitudinal change

Figure S6. Interactions of age group and *APOE* ε4 status on plasma Alzheimer’s disease biomarkers longitudinal change

Figure S7. Interactions of sex and *APOE* ε4 status on plasma Alzheimer’s disease biomarkers longitudinal change

Table S1. Self-reported diseases exclusion at baseline

Table S2. Comparison of AIC and BIC values for restricted cubic spline knot selection

Table S3. Associations of age, sex, *APOE* ε4 status with baseline plasma biomarkers of Alzheimer’s disease and longitudinal change

Table S4. Associations of *APOE* ε4 dose with baseline plasma biomarkers of Alzheimer’s disease and longitudinal change

Table S5. Interactions of age group and sex, age group and *APOE* ε4 status, sex and *APOE* ε4 status on baseline plasma Alzheimer’s disease biomarkers and longitudinal change

Table S6. Subgroup analyses

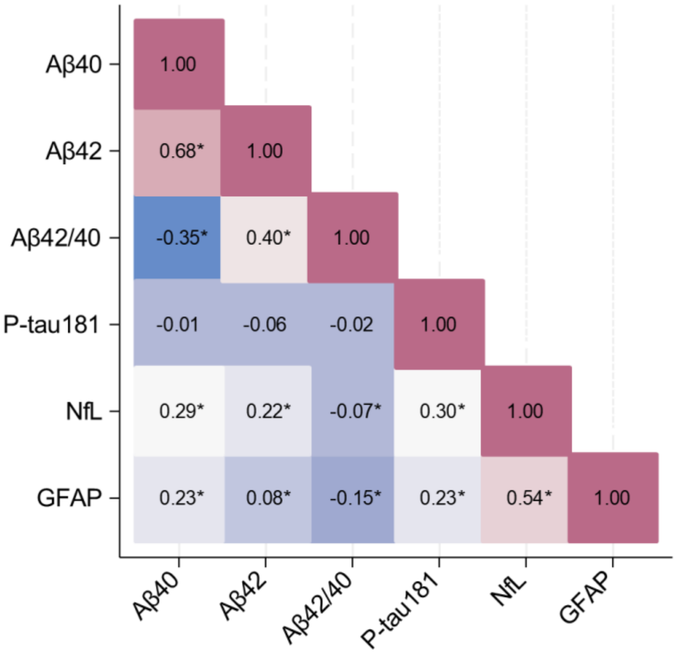


Figure S1. Pearson correlation between baseline plasma Alzheimer’s disease biomarkers

Note: Asterisks indicate $p<0.05$, $q <0.05$.

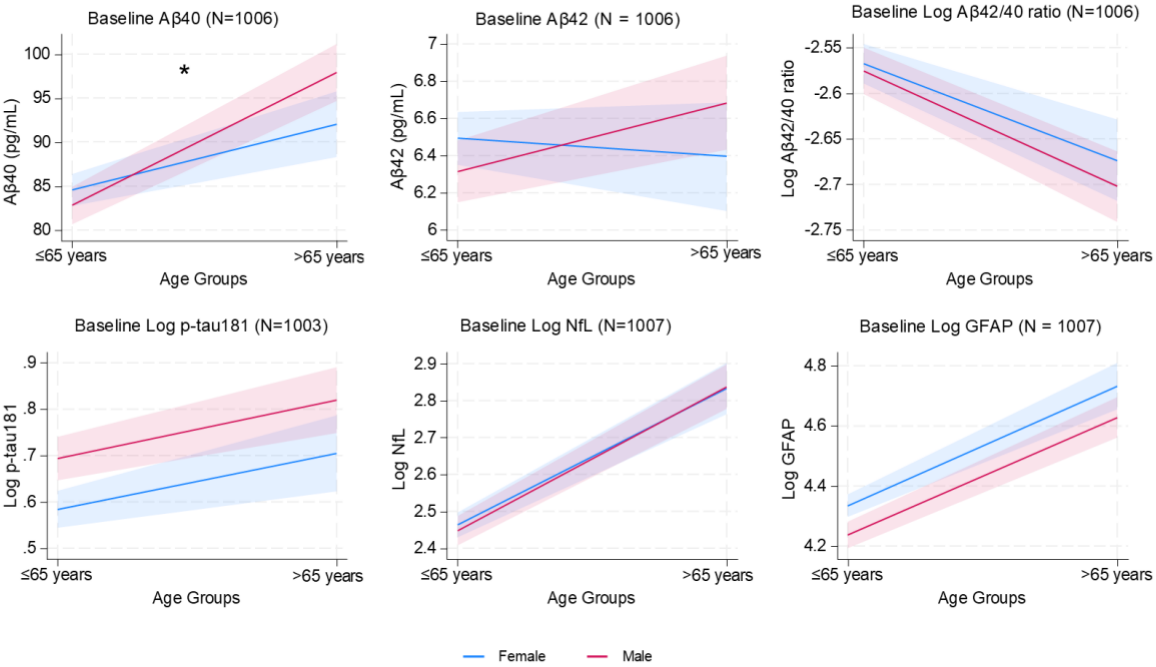


Figure S2. Interactions of age group and sex on baseline plasma Alzheimer’s disease biomarkers

Note: Asterisks indicate $P<0.05$, $q<0.05$. Unstandardised betas were estimated by linear regression model including interaction terms between age group (≤65 years as younger adults versus >65 years as older adults) and sex on baseline biomarkers. Models were adjusted for *APOE* ε4 status, deprivation index, smoking status, assessment centres, genetic arrays and the first ten principal components. A*β*, amyloid beta; p-tau, phosphorylated Tau; NfL, neurofilament light; GFAP, glial fibrillary acidic protein.

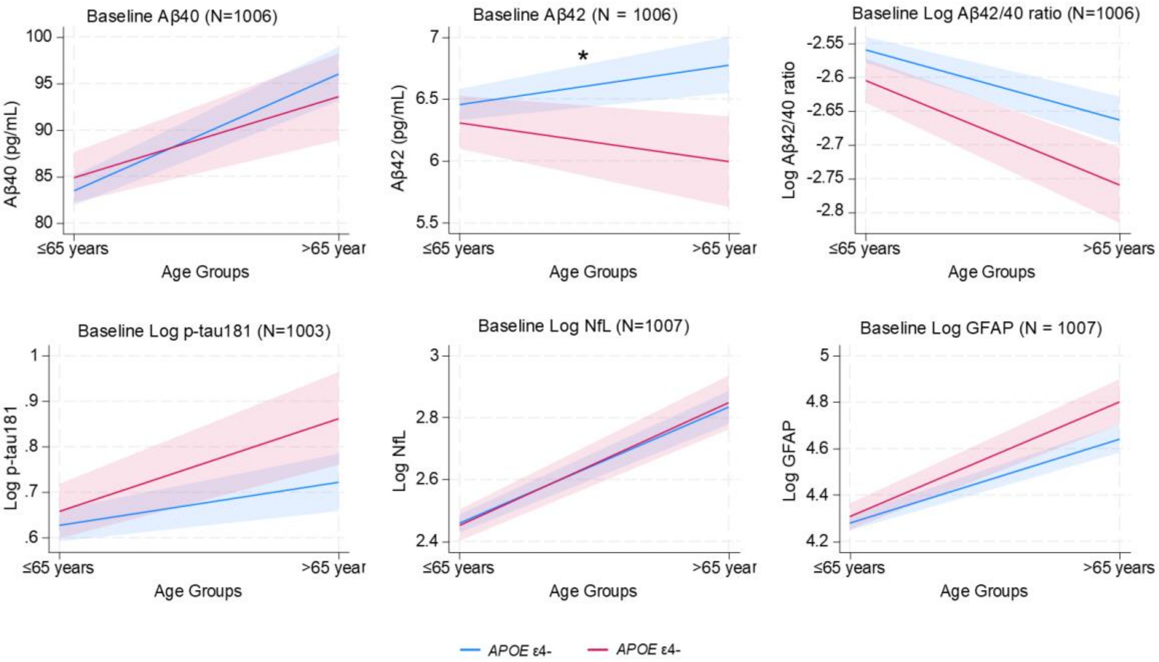


Figure S3. Interactions of age group and *APOE* ε4 status on baseline plasma Alzheimer’s disease biomarkers

Note: Asterisks indicate $P<0.05$, $q<0.05$. Unstandardised betas were estimated by linear regression model including interaction terms between age group (≤65 years as younger adults versus >65 years as older adults) and *APOE* ε4 status on baseline biomarkers. Models were adjusted for sex, deprivation index, smoking status, assessment centres, genetic arrays and the first ten principal components. A*β*, amyloid beta; p-tau, phosphorylated Tau; NfL, neurofilament light; GFAP, glial fibrillary acidic protein.

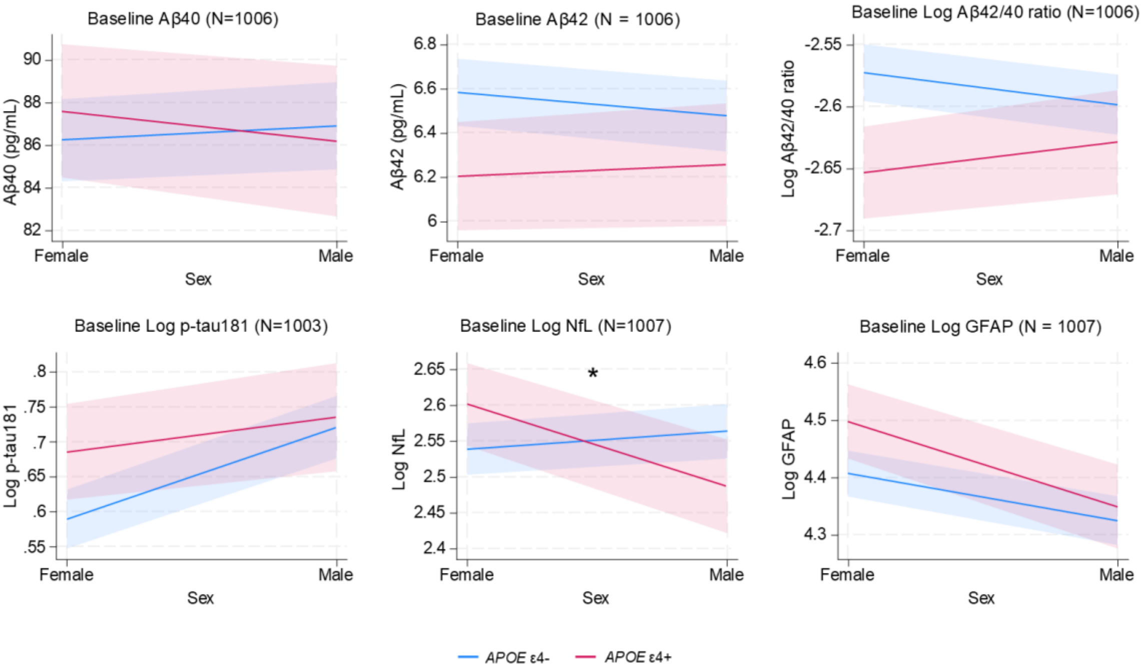


Figure S4. Interactions of sex and *APOE* ε4 status on baseline plasma Alzheimer’s disease biomarkers

Note: Asterisks indicate $P<0.05$, $q<0.05$. Unstandardised betas were estimated by linear regression model including interaction terms between sex and *APOE* ε4 status on baseline biomarkers. Models were adjusted for age group, deprivation index, smoking status, assessment centres, genetic arrays and the first ten principal components. A$\beta$, amyloid beta; p-tau, phosphorylated Tau; NfL, neurofilament light; GFAP, glial fibrillary acidic protein.

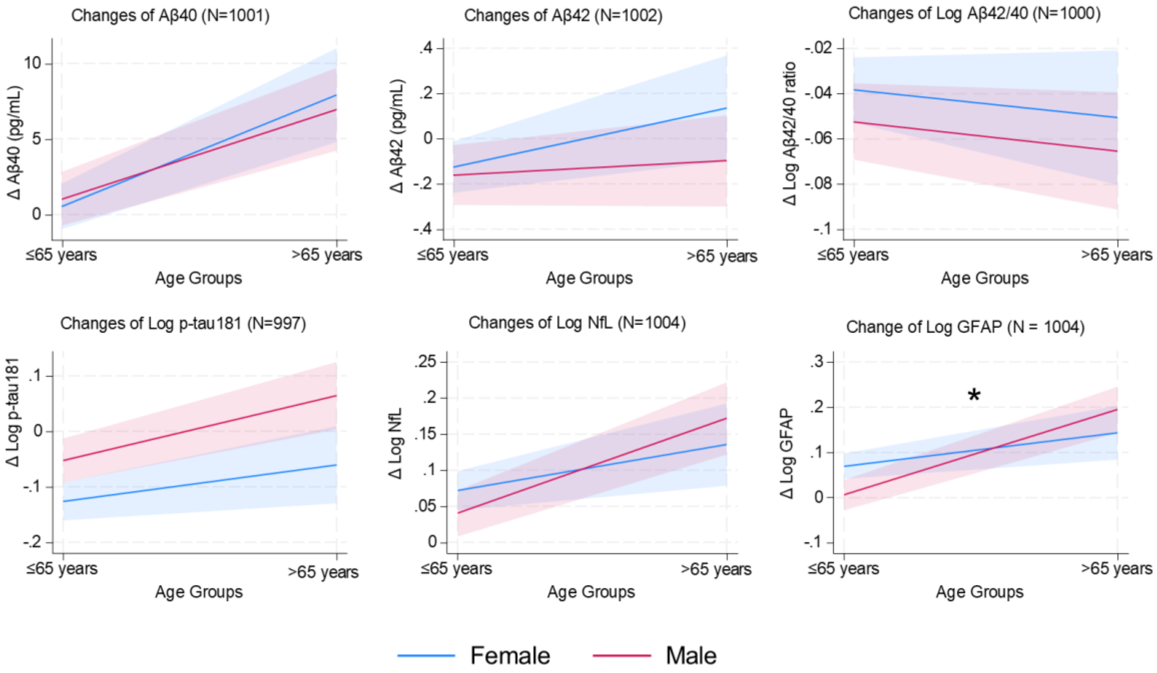


Figure S5. Interactions of age group and sex on plasma Alzheimer’s disease biomarkers longitudinal change

Note: Asterisks indicate $P<0.05$, $q<0.05$. Unstandardised betas were estimated by linear regression model including interaction terms between age group (≤65 years as younger adults versus >65 years as older adults) and sex on longitudinal change of biomarkers. Models were adjusted for corresponding baseline biomarkers, *APOE* ε4 status, time intervals, deprivation index, smoking status, assessment centres, genetic arrays and the first ten principal components. A*β*, amyloid beta; p-tau, phosphorylated Tau; NfL, neurofilament light; GFAP, glial fibrillary acidic protein.

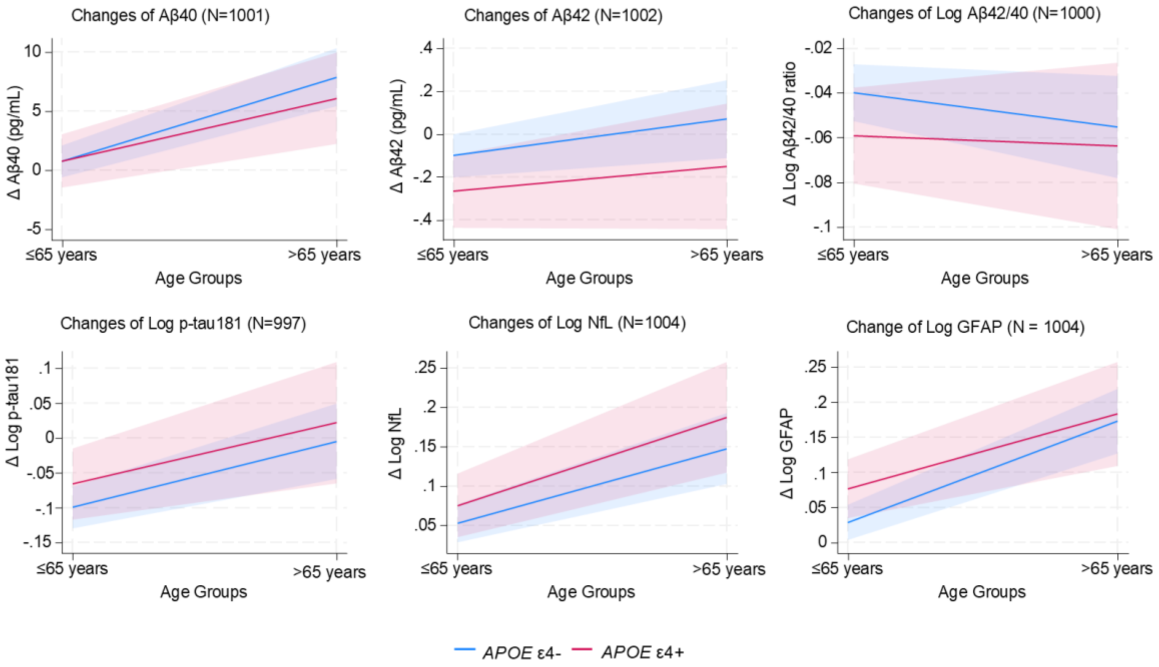


Figure S6. Interactions of age group and *APOE* ε4 status on plasma Alzheimer’s disease biomarkers longitudinal change

Note: Asterisks indicate $P<0.05$, $q<0.05$. Unstandardised betas were estimated by linear regression model including interaction terms between age group (≤65 years as younger adults versus >65 years as older adults) and *APOE* ε4 status on longitudinal change of biomarkers. Models were adjusted for corresponding baseline biomarkers, sex, time intervals, deprivation index, smoking status, assessment centres, genetic arrays and the first ten principal components. A*β*, amyloid beta; p-tau, phosphorylated Tau; NfL, neurofilament light; GFAP, glial fibrillary acidic protein.

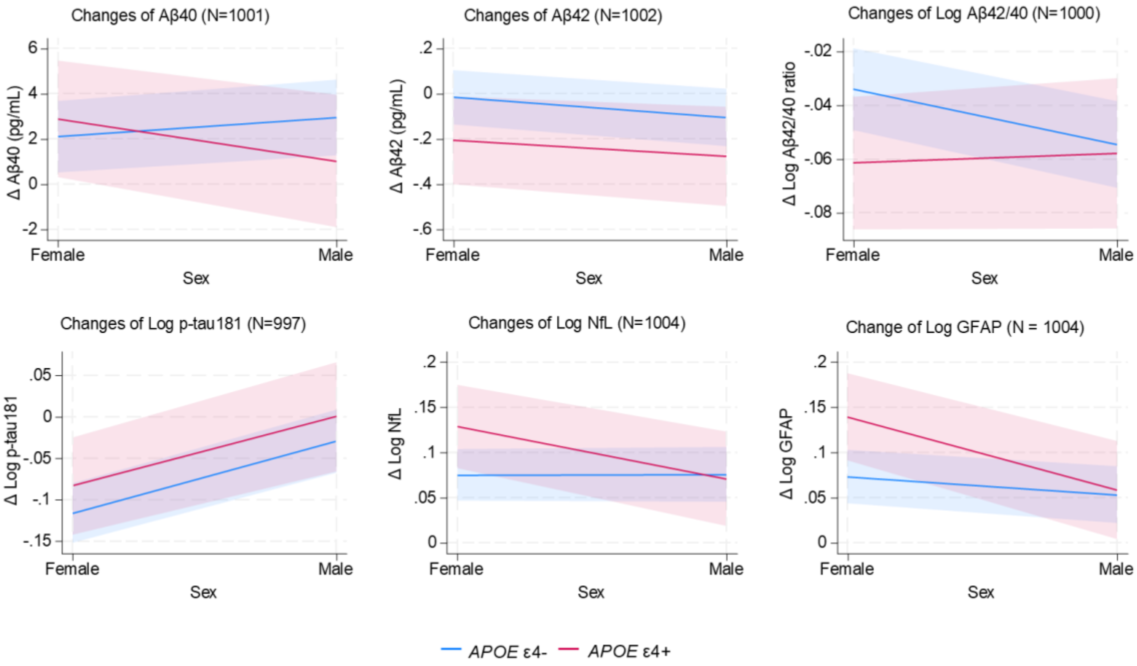


Figure S7. Interactions of sex and *APOE* ε4 status on plasma AD biomarkers longitudinal change

Note: Asterisks indicate $P<0.05$, $q<0.05$. Unstandardised betas were estimated by linear regression model including interaction terms between sex and *APOE* ε4 status on longitudinal change of biomarkers. Models were adjusted for corresponding baseline biomarkers, age group, time intervals, deprivation index, smoking status, assessment centres, genetic arrays and the first ten principal components. A*β*, amyloid beta; p-tau, phosphorylated Tau; NfL, neurofilament light; GFAP, glial fibrillary acidic protein.

Table S1. Self-reported diseases exclusion at baseline

| Self-reported diseases |
| --- |
| Brain cancer/primary malignant tumour |
| Brain haemorrhage |
| Brain/intracranial abscess |
| Cerebral aneurysm |
| Cerebral palsy |
| Chronic/degenerative neurological problem |
| Dementia/Alzheimer's disease/cognitive impairment |
| Encephalitis |
| Epilepsy |
| Head injury |
| Infection of nervous system |
| Ischaemic stroke |
| Meningeal cancer/malignant meningioma |
| Meningioma (benign) |
| Meningitis |
| Motor neurone disease |
| Multiple sclerosis |
| Neurological injury/trauma |
| Neuroma (benign) |
| Other demyelinating condition |
| Other neurological problem |
| Parkinson's disease |
| Spina bifida |
| Stroke |
| Subarachnoid haemorrhage |
| Subdural haematoma |
| Transient ischaemic attack |

Table S2. Comparison of AIC and BIC values for restricted cubic spline knot selection

| Outcome | Knots | AIC | BIC |
| --- | --- | --- | --- |
| **Baseline plasma biomarkers** | | | |
| Aβ40 | 3 Knots | 8799.78 | 8898.05 |
| Aβ42 | | 3698.45 | 3796.72 |
| Aβ42/40 | | -92.40 | 5.88 |
| p-tau181 | | 1113.68 | 1211.90 |
| NfL | | 698.28 | 796.57 |
| GFAP | | 966.59 | 1064.89 |
| Aβ40 | 4 Knots | 8799.32 | 8902.51 |
| Aβ42 | | 3695.62 | 3798.81 |
| Aβ42/40 | | -91.77 | 11.42 |
| p-tau181 | | 1114.81 | 1217.93 |
| NfL | | 700.15 | 803.36 |
| GFAP | | 968.50 | 1071.71 |
| Aβ40 | 5 Knots | 8800.64 | 8908.75 |
| Aβ42 | | 3696.82 | 3804.92 |
| Aβ42/40 | | -89.89 | 18.21 |
| p-tau181 | | 1111.27 | 1219.31 |
| NfL | | 701.79 | 809.91 |
| GFAP | | 970.53 | 1078.65 |
| **Change of plasma biomarkers** | | | |
| Aβ40 | 3 Knots | 8396.21 | 8499.29 |
| Aβ42 | | 3228.88 | 3331.98 |
| Aβ42/40 | | -926.45 | -823.38 |
| p-tau181 | | 781.10 | 884.10 |
| NfL | | 333.58 | 436.73 |
| GFAP | | 398.70 | 501.85 |
| Aβ40 | 4 Knots | 8398.12 | 8506.11 |
| Aβ42 | | 3230.79 | 3338.81 |
| Aβ42/40 | | -925.23 | -817.26 |
| p-tau181 | | 783.03 | 890.94 |
| NfL | | 335.26 | 443.32 |
| GFAP | | 399.97 | 508.03 |
| Aβ40 | 5 Knots | 8399.99 | 8512.89 |
| Aβ42 | | 3231.38 | 3344.30 |
| Aβ42/40 | | -933.69 | -820.81 |
| p-tau181 | | 784.34 | 897.15 |
| NfL | | 334.28 | 447.25 |
| GFAP | | 398.38 | 511.35 |

Note: A lower AIC or BIC suggests a model that efficiently balances goodness of fit with simplicity, preventing overfitting. Knots placed at Harrell's standard percentiles: 3 knots (10th, 50th, 90th); 4 knots (5th, 35th, 65th, 95th); 5 knots (5th, 27.5th, 50th, 72.5th, 95th). AIC, Akaike Information Criterion; BIC, Bayesian Information Criterion; Aβ, amyloid beta; p-tau, phosphorylated Tau; NfL, neurofilament light; GFAP, glial fibrillary acidic protein.

Table S3. Associations of age, sex, *APOE* ε4 status with baseline plasma biomarkers of Alzheimer’s disease and longitudinal change

| Outcome | Characteristics | N | Unstandardised beta | SE | Lower 95% CI | Upper 95% CI | *P* values | q |
|---|---|---|---|---|---|---|---|---|
| **Baseline plasma biomarkers** | | | | | | | | |
| A$\beta$40 | Age | 1006 | **0.794** | **0.088** | **0.622** | **0.966** | **<0.001*** | **<0.001** |
| A$\beta$40 | Female | 1006 | 0.120 | 1.229 | -2.291 | 2.531 | 0.922 | 0.922 |
| A$\beta$40 | *APOE* ε4+ | 1006 | 0.649 | 1.372 | -2.044 | 3.342 | 0.636 | 0.922 |
| A$\beta$42 | Age | 1006 | **0.016** | **0.007** | **0.003** | **0.030** | **0.020*** | **0.03** |
| A$\beta$42 | Female | 1006 | 0.080 | 0.097 | -0.110 | 0.271 | 0.408 | 0.408 |
| A$\beta$42 | *APOE* ε4+ | 1006 | **-0.305** | **0.108** | **-0.518** | **-0.092** | **0.005*** | **0.015** |
| A$\beta$42/40 | Age | 1006 | **-0.007** | **0.001** | **-0.010** | **-0.005** | **<0.001*** | **<0.001** |
| A$\beta$42/40 | Female | 1006 | 0.011 | 0.015 | -0.018 | 0.040 | 0.444 | 0.444 |
| A$\beta$42/40 | *APOE* ε4+ | 1006 | **-0.060** | **0.016** | **-0.093** | **-0.028** | **<0.001*** | **<0.001** |
| p-tau181 | Age | 1003 | **0.011** | **0.002** | **0.007** | **0.015** | **<0.001*** | **<0.001** |
| p-tau181 | Female | 1003 | **-0.103** | **0.027** | **-0.156** | **-0.050** | **<0.001*** | **<0.001** |
| p-tau181 | *APOE* ε4+ | 1003 | **0.062** | **0.030** | **0.003** | **0.121** | **0.041*** | **0.041** |
| NFL | Age | 1007 | **0.028** | **0.002** | **0.025** | **0.031** | **<0.001*** | **<0.001** |
| NFL | Female | 1007 | 0.023 | 0.022 | -0.019 | 0.066 | 0.283 | 0.424 |
| NFL | *APOE* ε4+ | 1007 | 0.007 | 0.024 | -0.041 | 0.055 | 0.768 | 0.768 |
| GFAP | Age | 1007 | **0.027** | **0.002** | **0.024** | **0.031** | **<0.001*** | **<0.001** |
| GFAP | Female | 1007 | **0.108** | **0.025** | **0.059** | **0.157** | **<0.001*** | **<0.001** |
| GFAP | *APOE* ε4+ | 1007 | **0.069** | **0.028** | **0.014** | **0.123** | **0.014*** | **0.014** |
| **Change of plasma biomarkers** | | | | | | | | |
| A$\beta$40 | Age | 1001 | **0.438** | **0.078** | **0.285** | **0.591** | **<0.001*** | **<0.001** |
| A$\beta$40 | Female | 1001 | -0.049 | 1.022 | -2.056 | 1.957 | 0.962 | 0.962 |
| A$\beta$40 | *APOE* ε4+ | 1001 | -0.278 | 1.141 | -2.517 | 1.960 | 0.807 | 0.962 |
| A$\beta$42 | Age | 1002 | **0.012** | **0.006** | **0.001** | **0.023** | **0.039** | **0.058** |
| A$\beta$42 | Female | 1002 | 0.090 | 0.077 | -0.062 | 0.242 | 0.244 | 0.244 |
| A$\beta$42 | *APOE* ε4+ | 1002 | **-0.178** | **0.087** | **-0.348** | **-0.009** | **0.039** | **0.058** |
| A$\beta$42/40 | Age | 1000 | -0.000 | 0.001 | -0.002 | 0.001 | 0.700 | 0.7 |
| A$\beta$42/40 | Female | 1000 | 0.015 | 0.010 | -0.004 | 0.034 | 0.125 | 0.194 |
| A$\beta$42/40 | *APOE* ε4+ | 1000 | -0.017 | 0.011 | -0.038 | 0.005 | 0.129 | 0.194 |
| p-tau181 | Age | 997 | **0.007** | **0.002** | **0.004** | **0.011** | **<0.001*** | **<0.001** |
| p-tau181 | Female | 997 | **-0.084** | **0.023** | **-0.129** | **-0.038** | **<0.001*** | **<0.001** |
| p-tau181 | *APOE* ε4+ | 997 | 0.034 | 0.026 | -0.016 | 0.085 | 0.186 | 0.186 |
| NFL | Age | 1004 | **0.008** | **0.002** | **0.005** | **0.011** | **<0.001*** | **<0.001** |
| NFL | Female | 1004 | 0.019 | 0.018 | -0.017 | 0.054 | 0.307 | 0.307 |
| NFL | *APOE* ε4+ | 1004 | 0.029 | 0.020 | -0.010 | 0.069 | 0.148 | 0.222 |
| GFAP | Age | 1004 | **0.011** | **0.002** | **0.008** | **0.014** | **<0.001*** | **<0.001** |
| GFAP | Female | 1004 | **0.043** | **0.019** | **0.006** | **0.081** | **0.024*** | **0.036** |
| GFAP | *APOE* ε4+ | 1004 | **0.044** | **0.021** | **0.002** | **0.085** | **0.039*** | **0.039** |

Note: Bold type indicates $P < 0.05$ and asterisks indicate q <0.05. Unstandardised betas and 95% confidence intervals were derived from linear regression models on baseline biomarkers and longitudinal change, adjusted for sex and *APOE* ε4 status for age model; adjusted for age and *APOE* ε4 status for sex models with male as reference;

adjusted age and sex for *APOE* ε4 status models with *APOE* ε4 non-carriers as reference; and deprivation index, smoking status, assessment centres, genetic arrays and the first ten principal components, additionally adjusted for time intervals in longitudinal changes models. A$\beta$, amyloid beta; p-tau, phosphorylated Tau; NfL, neurofilament light; GFAP, glial fibrillary acidic protein.

Table S4. Associations of *APOE* ε4 dose with baseline plasma biomarkers of Alzheimer’s disease and longitudinal change

| Outcome | *APOE* ε4 dose | N | Unstandardised beta | SE | Standardised beta | Lower 95% CI | Upper 95% CI | *P* values | q |
|---|---|---|---|---|---|---|---|---|---|
| **Baseline Plasma biomarkers** | | | | | | | | | |
| A*β*40 | 1 ε4 allele | 1006 | 0.137 | 2.902 | 0.007 | -0.130 | 0.144 | 0.923 | 0.923 |
| A*β*40 | 2 ε4 alleles | 1006 | 7.520 | 16.488 | 0.373 | -0.072 | 0.818 | 0.100 | 0.200 |
| A*β*42 | 1 ε4 allele | 1006 | **-0.308** | **-0.090** | **-0.200** | **-0.342** | **-0.058** | **0.006*** | **0.012** |
| A*β*42 | 2 ε4 alleles | 1006 | -0.262 | 0.447 | -0.170 | -0.631 | 0.290 | 0.468 | 0.468 |
| A*β*42/40 | 1 ε4 allele | 1006 | **-0.056** | **-0.022** | **-0.235** | **-0.375** | **-0.094** | **0.001*** | **0.002** |
| A*β*42/40 | 2 ε4 alleles | 1006 | **-0.126** | **-0.018** | **-0.534** | **-0.990** | **-0.078** | **0.022*** | **0.022** |
| p-tau181 | 1 ε4 allele | 1003 | 0.056 | 0.117 | 0.131 | -0.010 | 0.272 | 0.070 | 0.140 |
| p-tau181 | 2 ε4 alleles | 1003 | 0.134 | 0.331 | 0.312 | -0.145 | 0.768 | 0.180 | 0.180 |
| NFL | 1 ε4 allele | 1007 | 0.001 | 0.051 | 0.004 | -0.122 | 0.129 | 0.954 | 0.954 |
| NFL | 2 ε4 alleles | 1007 | 0.084 | 0.244 | 0.214 | -0.192 | 0.620 | 0.301 | 0.602 |
| GFAP | 1 ε4 allele | 1007 | **0.063** | **0.120** | **0.146** | **0.016** | **0.277** | **0.027** | **0.054** |
| GFAP | 2 ε4 alleles | 1007 | 0.141 | 0.324 | 0.327 | -0.096 | 0.749 | 0.129 | 0.129 |
| **Change of plasma biomarkers** | | | | | | | | | |
| A*β*40 | 1 ε4 allele | 1001 | -0.401 | 1.901 | -0.021 | -0.141 | 0.100 | 0.733 | 0.733 |
| A*β*40 | 2 ε4 alleles | 1001 | 1.358 | 8.818 | 0.071 | -0.319 | 0.462 | 0.721 | 0.733 |
| A*β*42 | 1 ε4 allele | 1002 | -0.163 | 0.012 | -0.121 | -0.250 | 0.009 | 0.067 | 0.134 |
| A*β*42 | 2 ε4 alleles | 1002 | -0.388 | 0.176 | -0.287 | -0.704 | 0.130 | 0.177 | 0.177 |
| A*β*42/40 | 1 ε4 allele | 1000 | -0.015 | 0.007 | -0.091 | -0.227 | 0.044 | 0.186 | 0.259 |
| A*β*42/40 | 2 ε4 alleles | 1000 | -0.041 | 0.030 | -0.251 | -0.688 | 0.186 | 0.259 | 0.259 |
| p-tau181 | 1 ε4 allele | 997 | 0.024 | 0.076 | 0.058 | -0.069 | 0.186 | 0.369 | 0.369 |
| p-tau181 | 2 ε4 alleles | 997 | **0.171** | **0.338** | **0.420** | **0.010** | **0.829** | **0.044** | **0.088** |
| NFL | 1 ε4 allele | 1004 | 0.024 | 0.065 | 0.083 | -0.056 | 0.222 | 0.241 | 0.241 |
| NFL | 2 ε4 alleles | 1004 | 0.096 | 0.228 | 0.325 | -0.126 | 0.776 | 0.157 | 0.241 |
| GFAP | 1 ε4 allele | 1004 | **0.044** | **0.087** | **0.144** | **0.005** | **0.283** | **0.042** | **0.084** |
| GFAP | 2 ε4 alleles | 1004 | 0.036 | 0.174 | 0.119 | -0.331 | 0.569 | 0.604 | 0.604 |

Note: Bold type indicates $P < 0.05$ and asterisks indicate $q < 0.05$. Unstandardised and standardised betas were derived from linear regression models of *APOE* ε4 dose on baseline biomarkers and longitudinal change with ε4 non-carriers as reference, adjusted age, sex, time intervals, deprivation index, smoking status, assessment centres, genetic arrays and the first ten principal components. A*β*, amyloid beta; p-tau, phosphorylated Tau; NfL, neurofilament light; GFAP, glial fibrillary acidic protein.

Table S5. Interactions of age group and sex, age group and *APOE* ε4 status, sex and *APOE* ε4 status on baseline plasma Alzheimer’s disease biomarkers and longitudinal change

| Outcome | Interaction terms | N | Unstandardised beta | SE | Standardised beta | Lower 95% CI | Upper 95% CI | *P* values | q |
| --- | --- | --- | --- | --- | --- | --- | --- | --- | --- |
| **Baseline Plasma biomarkers** | | | | | | | | | |
| A*β*40 | Age Group × Sex | 1006 | **-7.635** | **2.867** | **-0.379** | **-0.658** | **-0.100** | **0.008*** | **0.024** |
| A*β*40 | Age Group × *APOE* ε4 | 1006 | -3.912 | 3.207 | -0.194 | -0.506 | 0.118 | 0.223 | 0.334 |
| A*β*40 | *APOE* ε4 × Sex | 1006 | 2.103 | 2.803 | 0.104 | -0.169 | 0.377 | 0.453 | 0.453 |
| A*β*42 | Age Group × Sex | 1006 | **-0.469** | **0.225** | **-0.305** | **-0.591** | **-0.018** | **0.037** | **0.055** |
| A*β*42 | Age Group × *APOE* ε4 | 1006 | **-0.637** | **0.251** | **-0.414** | **-0.733** | **-0.094** | **0.011*** | **0.033** |
| A*β*42 | *APOE* ε4 × Sex | 1006 | -0.160 | 0.220 | -0.104 | -0.384 | 0.176 | 0.467 | 0.467 |
| A*β*42/40 | Age Group × Sex | 1006 | 0.021 | 0.034 | 0.089 | -0.196 | 0.374 | 0.539 | 0.539 |
| A*β*42/40 | Age Group × *APOE* ε4 | 1006 | -0.051 | 0.038 | -0.215 | -0.532 | 0.103 | 0.185 | 0.277 |
| A*β*42/40 | *APOE* ε4 × Sex | 1006 | -0.051 | 0.033 | -0.214 | -0.491 | 0.063 | 0.131 | 0.277 |
| p-tau181 | Age Group × Sex | 1003 | -0.005 | 0.063 | -0.012 | -0.298 | 0.275 | 0.936 | 0.936 |
| p-tau181 | Age Group × *APOE* ε4 | 1003 | 0.109 | 0.070 | 0.253 | -0.066 | 0.573 | 0.120 | 0.276 |
| p-tau181 | *APOE* ε4 × Sex | 1003 | 0.082 | 0.062 | 0.190 | -0.090 | 0.470 | 0.184 | 0.276 |
| NFL | Age Group × Sex | 1007 | -0.020 | 0.053 | -0.051 | -0.317 | 0.216 | 0.710 | 0.718 |
| NFL | Age Group × *APOE* ε4 | 1007 | 0.021 | 0.059 | 0.055 | -0.243 | 0.352 | 0.718 | 0.718 |
| NFL | *APOE* ε4 × Sex | 1007 | **0.139** | **0.052** | **0.355** | **0.096** | **0.614** | **0.007*** | **0.021** |
| GFAP | Age Group × Sex | 1007 | 0.008 | 0.060 | 0.018 | -0.253 | 0.289 | 0.896 | 0.896 |
| GFAP | Age Group × *APOE* ε4 | 1007 | **0.132** | **0.066** | **0.304** | **0.003** | **0.606** | **0.048** | **0.144** |
| GFAP | *APOE* ε4 × Sex | 1007 | 0.067 | 0.058 | 0.155 | -0.108 | 0.419 | 0.248 | 0.372 |
| **Change of Plasma biomarkers** | | | | | | | | | |
| A*β*40 | Age Group × Sex | 1001 | 1.423 | 2.379 | 0.074 | -0.170 | 0.319 | 0.550 | 0.55 |
| A*β*40 | Age Group × *APOE* ε4 | 1001 | -1.803 | 2.645 | -0.094 | -0.366 | 0.177 | 0.496 | 0.55 |
| A*β*40 | *APOE* ε4 × Sex | 1001 | 2.712 | 2.317 | 0.142 | -0.096 | 0.380 | 0.242 | 0.55 |
| A*β*42 | Age Group × Sex | 1002 | 0.198 | 0.179 | 0.147 | -0.114 | 0.407 | 0.269 | 0.807 |
| A*β*42 | Age Group × *APOE* ε4 | 1002 | -0.055 | 0.2 | -0.041 | -0.331 | 0.250 | 0.785 | 0.917 |
| A*β*42 | *APOE* ε4 × Sex | 1002 | -0.018 | 0.175 | -0.013 | -0.268 | 0.241 | 0.917 | 0.917 |
| A*β*42/40 | Age Group × Sex | 1000 | 0.001 | 0.023 | 0.006 | -0.266 | 0.277 | 0.968 | 0.968 |
| A*β*42/40 | Age Group × *APOE* ε4 | 1000 | 0.011 | 0.025 | 0.066 | -0.237 | 0.369 | 0.669 | 0.968 |
| A*β*42/40 | *APOE* ε4 × Sex | 1000 | -0.024 | 0.022 | -0.148 | -0.414 | 0.118 | 0.274 | 0.822 |
| p-tau181 | Age Group × Sex | 997 | -0.051 | 0.053 | -0.125 | -0.381 | 0.131 | 0.337 | 0.952 |
| p-tau181 | Age Group × *APOE* ε4 | 997 | -0.007 | 0.06 | -0.017 | -0.303 | 0.270 | 0.910 | 0.952 |

| | | | | | | | | | |
|---|---|---|---|---|---|---|---|---|---|
| p-tau181 | *APOE* ε4 × Sex | 997 | 0.003 | 0.052 | 0.008 | -0.244 | 0.260 | 0.952 | 0.952 |
| NFL | Age Group × Sex | 1004 | -0.068 | 0.042 | -0.230 | -0.512 | 0.052 | 0.110 | 0.24 |
| NFL | Age Group × *APOE* ε4 | 1004 | 0.017 | 0.047 | 0.058 | -0.256 | 0.373 | 0.716 | 0.716 |
| NFL | *APOE* ε4 × Sex | 1004 | 0.058 | 0.041 | 0.198 | -0.078 | 0.474 | 0.160 | 0.24 |
| GFAP | Age Group × Sex | 1004 | **-0.115** | **0.044** | **-0.375** | **-0.657** | **-0.094** | **0.009*** | **0.027** |
| GFAP | Age Group × *APOE* ε4 | 1004 | -0.038 | 0.049 | -0.125 | -0.441 | 0.191 | 0.438 | 0.438 |
| GFAP | *APOE* ε4 × Sex | 1004 | 0.061 | 0.043 | 0.200 | -0.076 | 0.476 | 0.155 | 0.232 |

Note: Asterisks indicate $P<0.05$, $q <0.05$. Unstandardised and standardised betas were estimated by linear regression model including interaction terms between age group (≤65 years as younger adults versus >65 years as older adults) and sex, age group and *APOE* ε4 status, *APOE* ε4 status and sex on baseline biomarkers and longitudinal change. Models were adjusted for deprivation index, smoking status, assessment centres, genetic arrays and the first ten principal components on baseline biomarkers models and additionally adjusted corresponding baseline biomarkers and time intervals in longitudinal changes models. A$\beta$, amyloid beta; p-tau, phosphorylated Tau; NfL, neurofilament light; GFAP, glial fibrillary acidic protein.

Table S6. Subgroup analyses

| Outcome | Subgroup | Unstandardised beta | SE | Standardised beta | Lower 95% CI | Upper 95% CI | *P* values | q |
|---|---|---|---|---|---|---|---|---|
| **Baseline plasma biomarkers levels** | | | | | | | | |
| A$\beta$40 | Female in age ≤ 65 years | 1.657 | 1.377 | 0.082 | -0.052 | 0.216 | 0.229 | 0.229 |
| A$\beta$40 | Female in age > 65 years | **-5.649** | **2.811** | **-0.280** | **-0.555** | **-0.005** | **0.046** | **0.092** |
| NFL | Male with *APOE* ε4+ | **-0.082** | **0.04** | **-0.203** | **-0.16** | **-0.004** | **0.039** | **0.078** |
| NFL | Female with *APOE* ε4+ | 0.061 | 0.034 | 0.160 | -0.005 | 0.127 | 0.072 | 0.072 |
| A$\beta$42 | ε4 carriers in age ≤ 65 years | -0.154 | 0.123 | -0.100 | -0.257 | 0.058 | 0.214 | 0.214 |
| A$\beta$42 | ε4 carriers in age > 65 years | **-0.775** | **0.234** | **-0.503** | **-0.803** | **-0.204** | **0.001*** | **0.002** |
| **Change of plasma biomarkers** | | | | | | | | |
| GFAP | Female in age ≤ 65 years | **0.062** | **0.020** | **0.204** | **0.073** | **0.335** | **0.002*** | **0.004** |
| GFAP | Female in age > 65 years | -0.049 | 0.047 | -0.159 | -0.464 | 0.146 | 0.306 | 0.306 |

Note: Bold type indicates $P < 0.05$ and asterisks indicate q <0.05. Unstandardised and standardised betas were derived from linear regression models on baseline A$\beta$40, A$\beta$42 and NfL and longitudinal change of GFAP, respectively, by subgroup analyses stratified by age group or sex, adjusted for deprivation index, smoking status, assessment centres, genetic arrays and the first ten principal components. A$\beta$, amyloid beta; p-tau, phosphorylated Tau; NfL, neurofilament light; GFAP, glial fibrillary acidic protein.
